# A Digital Interface to Provide Structured Feedback on Clinical and Technology-Based Assessments During Inpatient Neurorehabilitation: Preliminary Results on Feasibility and Usability

**DOI:** 10.64898/2026.12.21.26371095

**Authors:** Nadine Domnik, Ramona Sylvester, Jens Bansi, Benjamin Risch, Daniel Riese, Roman Gonzenbach, Olivier Lambercy

## Abstract

Clinical and technology-based assessments are performed repeatedly during neurorehabilitation, but patients rarely receive structured feedback on their results. RehaLink, a tablet application co-designed with patients and clinicians, was developed with the goal of presenting both types of results together during consultations. We investigate here (i) the feasibility of delivering feedback with RehaLink, (ii) its usability and whether its feedback is understood, and (iii) whether patients want such feedback during their stay at a rehabilitation clinic. Inpatients after stroke or with multiple sclerosis were assessed at admission, mid-stay, and discharge with clinical assessments and the Virtual Peg Insertion Test, a technology-based upper limb assessment. They were randomized to feedback with RehaLink after each assessment session or to standard care without structured feedback. In the 11 of 21 participants who received structured feedback, all 33 planned feedback sessions were held within the therapists’ regular time windows. At discharge, they rated RehaLink as usable (mHealth App Usability Questionnaire, median 6.50 of 7) and all understood the feedback it provided. All 20 participants assessed at discharge wanted feedback on their assessments, most often to track their progress, and 14 wanted it both via a digital user interface and from staff. This supports testing the effects such feedback could have on motivation and adherence to rehabilitation.

## I. INTRODUCTION

Clinical assessments are performed routinely during neurorehabilitation, typically at admission and discharge. However, the information they provide is often underused for informing patients and updating therapy plans [1]–[3].

Clinical scales suffer from known limitations, such as floor and ceiling effects [4], [5]. While technology-based assessments, such as the Virtual Peg Insertion Test (VPIT) [6], [7], can quantify different aspects of movement quality [8], [9] and address some of these shortcomings, their clinical adoption remains limited [10]. This is partly because the results can be abstract and difficult to interpret, limiting their use for providing feedback to patients on the progress of their rehabilitation [3], [10].

Feedback on performed assessments could benefit both patients and clinicians. For patients, understanding their own progress could support engagement. In qualitative studies, stroke survivors asked for regular, objective information on their progress [1] and found measurable change in their outcome measures encouraging [11]. Engagement matters, as poor participation in inpatient rehabilitation goes with smaller functional gains [12] and expectations about one’s own performance influence motor performance and learning [13]. For clinicians, assessment results should inform the therapy plan, decided together with the patient [14]. Precise measures of function collected repeatedly over time could support such decisions and are the basis of precision rehabilitation, which tailors the type and timing of interventions to each individual with the aim of optimizing function [15]. These benefits depend on how the results are presented. In practice, they are documented in electronic health records, which are not well designed for use by patients and clinicians [16] and lack features to summarize and visualize the data in an intuitive way [3]. The results are therefore hard to communicate during consultations, and stroke survivors described the feedback they did receive as vague or full of clinical jargon [1], [2]. Earlier approaches have addressed only parts of this need. In inpatient stroke rehabilitation, trials fed back walking metrics only, either as walking speed measured over 10 m each day [17] or as walking activity recorded by sensors and passed on by therapists [18], [19]. In outpatient care of multiple sclerosis (MS) and Parkinson’s disease, neurologists discussed the disease with patients using dashboards of clinical scores, imaging, and laboratory values [16], [20] or instrumented gait analyses [21]. In MS, patients also received summaries of self-administered tablet-based tests [22]. These tools were built for the neurology consultation and follow the disease over months or years, not the functional progress that matters during a short rehabilitation stay. Whether patients understood the results was rarely assessed. Recent patient-facing displays of digital measures were designed and evaluated with artificial or example data [23], [24], and some patients found such data hard to understand because they were not their own [24]. To our knowledge, no study has fed back the full battery of routine clinical assessments to neurorehabilitation inpatients repeatedly during their stay, and assessed whether patients understand and want such feedback.

In previous work, we developed RehaLink, a tablet-based application that presents a patient’s clinical and technology-based assessment results in one structured format for use during consultations. It was co-designed with 17 inpatients with MS and 15 clinicians and showed high usability, but was tested with mock data only [3]. In the present work, we used RehaLink with patients’ own results during an inpatient stay, a prerequisite for testing whether such feedback affects patients’ motivation, adherence, and satisfaction. First, however, it is essential to establish (i) the feasibility of delivering feedback about performed assessments in routine clinical care, (ii) the usability of RehaLink and whether its content is understood, and (iii) whether patients even desire to receive routine feedback through a digital user interface alongside feedback from staff.

## II. METHODS

### A. Design and Participants

The data used in this work were collected as part of a larger study, which investigates the effects of providing structured, digital feedback about performed clinical and technology-based assessments on motivation, adherence, and satisfaction in neurorehabilitation inpatients. It is a single-center, longitudinal study at Kliniken Valens, Switzerland. Adults with stroke or MS in inpatient rehabilitation are allocated to two arms by randomization stratified by diagnosis and severity. Stroke and MS were chosen as contrasting cases. After stroke, recovery is fastest in the first weeks [25], so assessment results during rehabilitation are likely to improve. MS is a chronic condition with lifelong rehabilitation, and results may stagnate or even worsen, for example with fatigue or disease progression [26]. Feedback on these results may therefore affect motivation differently in the two groups. In addition, RehaLink was co-designed with inpatients with MS because of the clinic’s large MS rehabilitation program, and including stroke addresses the limited generalizability of that first evaluation [3]. Inclusion criteria are acute or subacute stroke, or MS with an Expanded Disability Status Scale (EDSS) score of 2 to 6.5; an expected inpatient stay of at least three weeks; a Functional Ambulation Categories (FAC) score of at least 3, i.e., walking with supervision or independently; the ability to lift the arm against gravity and to grasp an object; and sufficient cognition to understand instructions. One arm receives standard clinical care, i.e., sessions with a patient coach, in which they can speak about anything related to their clinical stay. The other arm receives structured feedback about performed assessments from clinical staff, using the tablet-based application RehaLink.

The present work includes participants admitted between February and August 2026. The study is conducted in accordance with the Declaration of Helsinki and was approved by the Ethics Committee of Eastern Switzerland (EKOS; BASEC no. 2025-00632). All participants provided written informed consent.

### B. RehaLink

RehaLink is a tablet-based application that was co-developed with clinicians and patients and is described in detail in [3] (Fig. 1). It was developed for use during patient consultations and displays the results of performed clinical and technology-based assessments. Results are grouped by body region and can be filtered by functional categories based on the International Classification of Functioning, Disability and Health (ICF) and refined with clinicians. The color-coded results can be shown in a normative mode, which compares the patient’s performance with assessment-specific normative data adjusted for age, gender, and, where relevant, handedness. A progress mode shows the change since admission relative to the minimal detectable change (MDC) or, where unavailable, the minimal clinically important difference (MCID).

**Fig 1.**
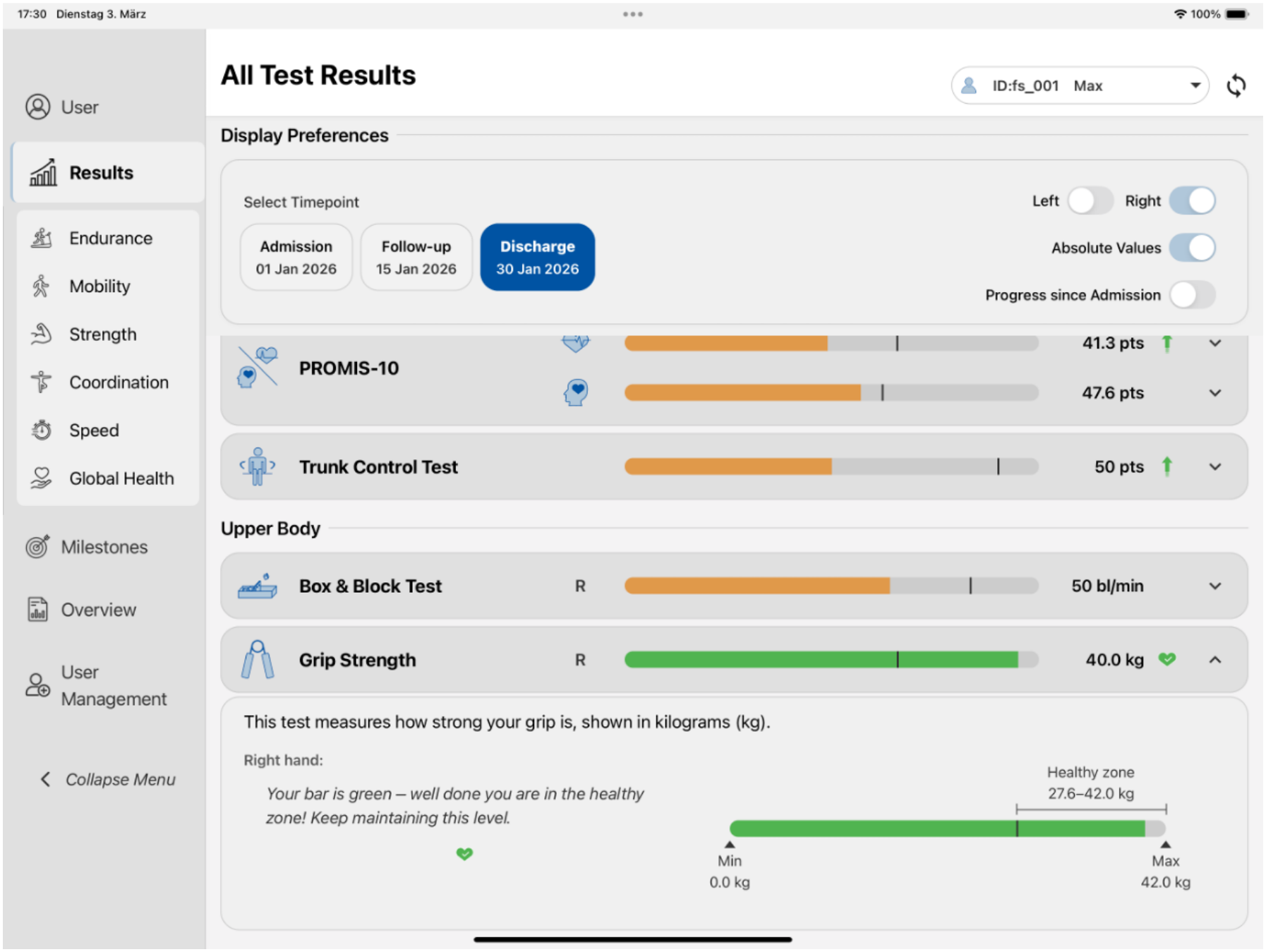
RehaLink results screen in normative mode, adapted from [3] (© Domnik et al., originally published in JMIR Rehabil. Assist. Technol., rehab.jmir.org/2026/1/e85072, CC BY 4.0). Results are grouped by body region and can be filtered by functional category (left). Color-coded bars compare the patient’s results with normative data, and drop-down menus explain each assessment. A switch at the top changes to the progress mode.

### C. Study Procedures

Clinical assessments are part of routine care at admission and discharge at Kliniken Valens [3]. RehaLink assigns them to the functional categories shown in Fig. 1: global health (Cumulative Illness Rating Scale (CIRS), Functional Independence Measure (FIM), EuroQol 5-Dimension visual analog scale (EQ-5D VAS), Patient-Reported Outcomes Measurement Information System Global Health (PROMIS-10) physical and mental health), mobility (Timed Up and Go (TUG), 10-meter walk test (10MWT), 2-minute walk test (2MWT)), endurance (6-minute walk test (6MWT)), coordination (Box and Block Test (BBT)), and strength (grip strength, Jamar dynamometer). For the study, the TUG, FAC, 10MWT, 2MWT, 6MWT, BBT, and grip strength are repeated at mid-stay, and the VPIT is performed at all three time points (admission, mid-stay, discharge). The VPIT is a technology-based upper-limb assessment that combines a haptic device with a virtual environment, in which nine pegs must be placed into nine holes as quickly and accurately as possible [6], [7]. During the test, kinetic and kinematic parameters are recorded, from which 10 digital health metrics quantifying different aspects of movement quality are computed [7].

The test is performed three times per session. The clinical results are entered into RehaLink by hand, as a connection to the hospital information system is not possible within a research study, whereas the VPIT results are imported automatically. One to three days after each assessment session, participants in the intervention arm attend a feedback session with a therapist, in which they operate the tablet themselves, can navigate the whole RehaLink application, and receive a printed overview of their results. The therapist adapts the support to each participant’s needs and answers their questions. Participants in the control arm attend their session with the patient coach. The feedback and patient-coach sessions both take place in the therapists’ regular time windows. All participants complete questionnaires on their own after each of the sessions, with therapists available in case of questions.

### D. Outcome Measures

Feasibility of delivering the feedback was assessed by the proportion of planned feedback sessions held and questionnaires completed. As technology-based assessments are not yet part of clinical routine, the completion of the three VPIT repetitions per session was also reported.

Usability of RehaLink was assessed at discharge in the intervention arm with the German version [27] of the mHealth App Usability Questionnaire (mAuQ) for standalone apps [28]: 18 items rated from 1 (disagree) to 7 (agree), forming the subscales ease of use, interface and satisfaction, and usefulness. Understanding was assessed in the intervention arm after every session with four study-specific items rated from 1 (strongly disagree) to 5 (strongly agree): the feedback in the interface is informative, the feedback was understood, the VPIT measures are informative, and the printed overview is helpful.

Finally, both study arms rated on the same scale whether they would like to routinely receive feedback on performed assessments, separately via a digital user interface and from clinical staff. Participants also indicated why they would want feedback (five predefined reasons or other, several possible).

### E. Data Analysis

Given the preliminary sample, data were analyzed descriptively, without statistical tests between arms. Questionnaire scores were summarized as median and interquartile range (IQR). Feasibility measures, agreement (rating 4 or 5) with the understanding items and with the item on routine feedback, and reasons for wanting feedback were reported as counts and percentages of each arm. Unless stated otherwise, questionnaire results refer to discharge. Analyses were performed in Python 3.12 with pandas 2.2.

## III. RESULTS

### A. Participants

In total, 21 participants were included: 11 in the intervention arm (5 with MS, 6 with stroke) and 10 in the control arm (6 with MS, 4 with stroke). Their characteristics at admission are shown in Table I. All three sessions were completed by 20 participants. One control participant with stroke left the clinic early after the admission session, for reasons unrelated to the study. The admission and discharge sessions were a median of 17 [16, 22] days apart.

**TABLE I.** Participants at Admission.

|  | Intervention |  | Control |  |
|  | MS | Stroke | MS | Stroke |
|---|---|---|---|---|
| Participants, *n* | 5 | 6 | 6 | 4 |
| Age, years | 48 [40, 51] | 65 [60, 71] | 63 [50, 66] | 66 [58, 74] |
| Female, *n* | 5 | 2 | 5 | 0 |
| EDSS | 4.5 [4.0, 5.0] | – | 4.0 [3.0, 5.8] | – |
| NIHSS<sup>*a*</sup> | – | 1 (0–6) | – | 1.5 (1–3) |
| Time since onset<sup>*b*</sup> | 17 [13, 23] | 8 [7, 45] | 16 [5, 32] | 15 [10, 44] |
| FAC<sup>*a*</sup> | 4 (4–5) | 4 (4–5) | 4 (3–5) | 4.5 (3–5) |

Median [IQR]. <sup>*a*</sup>Median (range). <sup>*b*</sup>Years (MS) or days (stroke). Missing values: time since onset 3. EDSS, Expanded Disability Status Scale; FAC, Functional Ambulation Categories; IQR, interquartile range; NIHSS, National Institutes of Health Stroke Scale.

### B. Feasibility

In the intervention arm, all 33 planned feedback sessions were held, and the questionnaires were completed after each of them. In the control arm, the session with the patient coach and the questionnaires were documented for 27 of 28 sessions. The missing one was the admission session of the participant who left the clinic early. The VPIT was performed in all 61 sessions (three for each of the 20 participants who completed the study and the admission session of the participant who left early), and all three repetitions were completed in 52 of them. Where fewer were completed, fatigue was the most frequent reason, and all 4 participants concerned completed more repetitions at discharge than at admission.

### C. Usability and Understanding

The mAuQ was completed by 11 of 11 participants in the intervention arm at discharge (Fig. 2(a)). Their median score was 6.50 [5.42, 6.86] of 7 (range 4.00–7.00). The median subscale scores were 6.60 (range 3.40–7.00) for ease of use, 6.86 (4.14–7.00) for interface and satisfaction, and 6.50 (4.17–7.00) for usefulness. Regarding understanding (Fig. 2(b)), 11 of 11 participants agreed that the feedback in the RehaLink interface was informative and 11 that they understood it. The VPIT measures were rated informative by 10 and the printed overview helpful by 10. On each of these two items, 1 participant was neutral.

**Fig 2.**
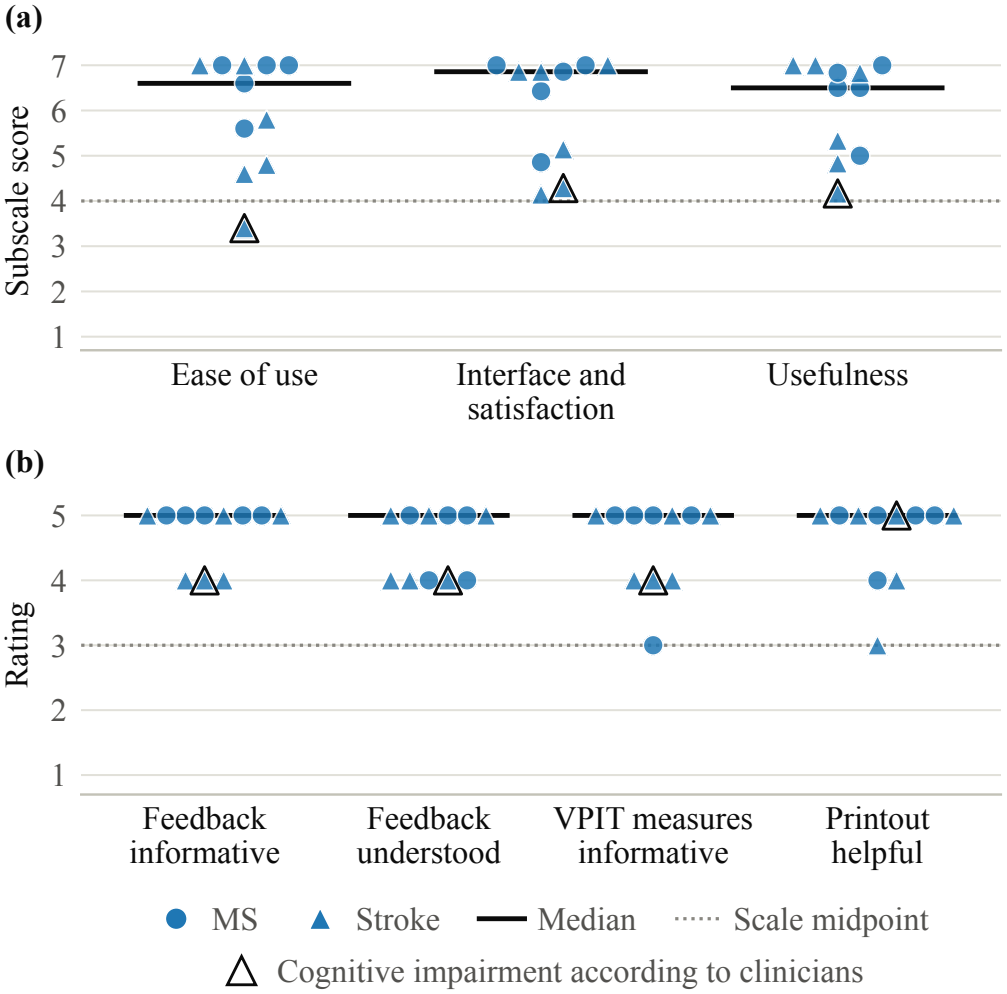
Usability and understanding of RehaLink at discharge (*n* = 11). (a) mAuQ subscale scores, from 1 (disagree) to 7 (agree). (b) Ratings of the understanding items: feedback in the interface informative, feedback understood, VPIT measures informative, and printed overview helpful, from 1 (strongly disagree) to 5 (strongly agree). Markers are participants, horizontal lines medians. The dotted line marks the scale midpoint. In the circled participant, clinicians noticed cognitive impairment after inclusion.

### D. Desire for Routine Feedback

At discharge, 20 of 20 participants wanted feedback on their assessments (Fig. 3(a)). The most frequent reasons were to track their progress (18), to understand their condition (15), and to be involved in decisions (14; Fig. 3(b)). Asked how they would like to receive it routinely, 14 of 20 desired feedback both via a digital user interface and from staff (rating 4 or 5; Fig. 4(a)). No participant rated both channels below neutral at any session. In the intervention arm, 9 of 11 desired feedback via the digital user interface and 10 from staff, compared with 9 and 7 at admission (Fig. 4(b)). In the control arm, which had not seen the interface, 6 of 9 desired feedback via a digital user interface and 8 of 9 from staff.

**Fig 3.**
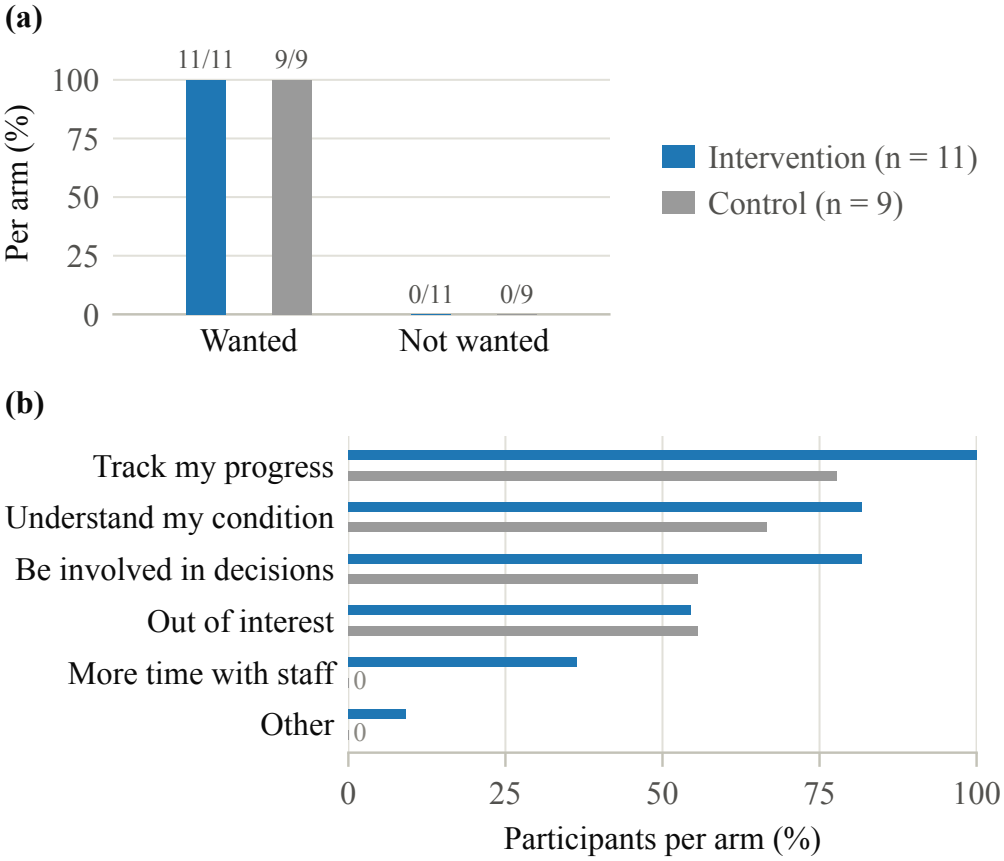
Desire for feedback at discharge, as percentage of each arm. (a) Participants who wanted and did not want feedback on their assessments. (b) Reasons for wanting feedback (several possible).

**Fig 4.**
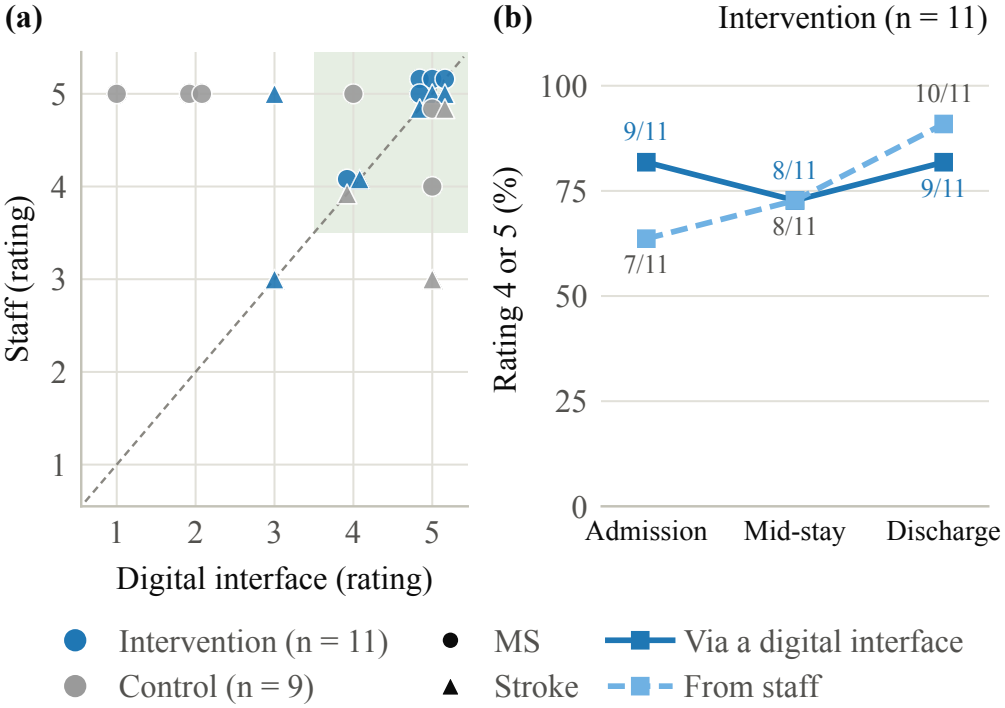
Desire for routine feedback via a digital user interface and from staff, rated from 1 (strongly disagree) to 5 (strongly agree). (a) Ratings at discharge, one marker per participant. Control participants had not seen the interface. The shaded area marks agreement with both channels, the dashed diagonal equal ratings. (b) Intervention arm: participants rating 4 or 5 at admission, mid-stay and discharge, with counts.

## IV. DISCUSSION

The objectives of this study were to investigate (i) the feasibility of delivering feedback with RehaLink during inpatient neurorehabilitation, (ii) its usability and whether its feedback is understood, and (iii) whether patients want such feedback. Structured feedback on assessment results was successfully provided using RehaLink after every assessment session performed in the intervention arm. All participants rated the feedback informative and understood it. This shows that it is feasible to communicate results of clinical and technology-based assessments to neurological patients in a format they understand, within routine inpatient care. Unlike earlier inpatient trials, which fed back walking metrics only [17]–[19], and outpatient tools built for the neurology consultation [16], [20], [22], RehaLink follows functional progress during the inpatient stay, with the full battery of clinical assessments routinely performed at admission and discharge and a technology-based assessment. It was co-designed with patients and clinicians, and patients could operate it themselves in a feedback session with a therapist. The VPIT was performed in every session and, together with the clinical battery, provided the standardized, longitudinal measures of function on which precision rehabilitation builds [15]. Precision rehabilitation should also involve patients, yet ways to build a shared understanding with them are still lacking [29]. RehaLink offers one such way, presenting the VPIT measures in lay terms [3], and most participants rated them informative. To our knowledge, this is the first study to feed back the results of the full battery of routine clinical assessments to neurorehabilitation inpatients repeatedly during their stay.

Participants rated RehaLink as usable, in line with its first evaluation [3]. Of the three mAuQ subscales, ease of use varied most, with slightly lower ratings from some participants after stroke than from those with MS (Fig. 2(a)). The lowest score came from the participant in whom clinicians noticed cognitive impairment after inclusion (Fig. 2). This participant was neutral about RehaLink overall and about whether it was easy to use. Two items lowered the ease-of-use score, learning the app and undoing mistakes, consistent with lower cognitive scores going with less successful tablet use after stroke [30]. Apart from this participant, all rated ease of use above neutral, including those after stroke. This matches the earlier study, which included only patients with MS and named sufficient cognitive capacity to use a tablet as the only prerequisite for using RehaLink.

Even the participant with cognitive impairment understood the feedback, which supports the way RehaLink displays results. Participants also received their results as a printed overview, which most found helpful. Patients have asked for such written results before, including stroke survivors discussing their rehabilitation assessments in focus groups [1] and many patients with MS who were asked how they would like to receive their gait analysis results [23].

All participants wanted feedback on their assessments, including those in the control arm who had not used RehaLink. This shows a clear need for structured feedback on assessment results during neurorehabilitation, where discussing results with patients is recommended practice [14]. Participants most often wanted it to track their progress, to understand their condition, and to be involved in decisions. Earlier qualitative studies in stroke rehabilitation found the same wish to follow one’s progress [1], [11]. More time with staff was rarely a reason (4 of 20), suggesting that participants valued the feedback for its content rather than for additional time with staff.

Most participants wanted feedback both via a digital user interface and from staff, including control participants who had not seen the interface. In the intervention arm, the wish for feedback from staff grew from admission to discharge, while that for feedback via the interface stayed high. As participants in this arm explored RehaLink themselves during a session with a therapist who answered their questions, their ratings may reflect the combination of the interface and the therapist’s support. This fits the design of RehaLink for consultations in which patients and clinicians view the results together. Patients and clinicians also valued such joint viewing with a different tool used in outpatient MS care [16].

This work reports preliminary results from a single center, with a small sample and descriptive analyses. Cognition was not formally assessed at inclusion. After clinicians noticed cognitive impairment in one participant, the Montreal Cognitive Assessment (MoCA) was added to the assessments of subsequent participants. These results, and their relation to usability and understanding, will be explored in subsequent analyses. Clinical results were entered into RehaLink by hand, which adds preparation time. If RehaLink is adopted in clinical practice after the study, a connection to the hospital information system, as already planned [3], would remove this step.

Future work will investigate whether routine feedback with RehaLink increases patients’ motivation, adherence, and satisfaction, and whether clinicians consider the feedback useful for their decisions. Future versions could extend RehaLink with results from other therapies, such as neuropsychology and speech therapy.

## V. CONCLUSIONS

Structured feedback on patients’ own clinical and technology-based assessment results can be integrated into routine inpatient neurorehabilitation. Patients after stroke and with MS could use RehaLink and understood its feedback, and they wanted such feedback alongside the conversation with staff. Tools such as RehaLink can therefore help clinicians meet patients’ clear need for feedback on their assessments.

## Data Availability

All data produced in the present study are available upon reasonable request to the authors.

## ACKNOWLEDGMENT

The authors thank all participants for taking part in this study, and the therapists and patient coaches at Kliniken Valens who conducted the assessments and the feedback and patient-coach sessions.

